# Temperature-associated seasonality of scrub typhus, Japanese spotted fever, and severe fever with thrombocytopenia syndrome in Japan, 2013–2025: a nationwide ecological time-series study

**DOI:** 10.64898/2026.12.22.26371306

**Authors:** Satoshi Kutsuna

## Abstract

**Background:** Scrub typhus, Japanese spotted fever (JSF), and severe fever with thrombocytopenia syndrome (SFTS) are acarine-borne zoonoses with distinct seasonal and geographic patterns in Japan. We compared their temperature-associated timing, regional variation in scrub typhus, and changes in the reporting footprint of SFTS.

**Methodology/Principal Findings:** We analyzed prefecture-level notifications from 2013–2025 on an equally spaced 678-week grid, using distributed lag non-linear models with region-specific seasonal adjustment, meta-analysis, and rolling-origin cross-validation. Among 5,462 scrub typhus, 4,906 JSF, and 1,246 SFTS reconciled notifications, the national temperature associations differed by disease: scrub typhus had an interior maximum at a cool-temperate 14.5°C, JSF rose toward the upper boundary without an interior maximum, and SFTS showed a broad warm-season plateau. For scrub typhus, the pooled season-adjusted curve retained a cool-temperate maximum (≈13.5°C), although adjusted region-specific optima were poorly identified. Within-season anomaly associations were imprecise, and we found no clear evidence that temperature improved out-of-sample prediction beyond calendar season. The reporting footprint of SFTS broadened from 13 to 32 prefectures; the increase persisted after standardization for annual notification volume, and the centroid shifted northward and, less consistently, eastward.

**Conclusions/Significance:** For scrub typhus, the pooled season-adjusted curve retained a cool-temperate maximum, although adjusted region-specific optima were poorly identified. We interpret this as a pooled, temperature-indexed seasonal regularity rather than evidence of a region-specific causal thermal optimum. The reporting footprint of SFTS broadened after standardization for annual notification volume. These observational findings do not establish a causal thermal mechanism or climate-driven range expansion; they offer a temperature-indexed characterization of seasonal timing that may inform regional surveillance if validated prospectively, with relevance to the temperate margins of endemic areas across East and Southeast Asia.

**Author Summary:** Ticks and mites transmit important infections in Japan, but the time of year when people become ill differs greatly among diseases and regions. We examined thirteen years of nationwide reports of scrub typhus, Japanese spotted fever, and severe fever with thrombocytopenia syndrome together with weekly temperature data. We found distinct temperature-associated seasonal patterns. Scrub typhus reports were most frequent at cool-temperate temperatures, whereas the two tick-borne infections occurred mainly during warmer periods. When we combined the regions statistically and adjusted for the time of year, the temperature most associated with scrub typhus reports stayed within a cool range overall, even though the disease peaks in spring in northern Japan and in late autumn in the west. Estimates for individual regions were uncertain, and temperature did not clearly predict week-to-week changes better than the calendar alone. Reports of severe fever with thrombocytopenia syndrome occurred in a growing number of prefectures and shifted northward; this geographic broadening persisted after standardizing the annual notification volume. These observational findings do not prove that temperature alone determines transmission, because vector ecology, human activity, testing, and reporting also vary seasonally. They offer a temperature-indexed description of seasonal timing that may help regional surveillance if validated prospectively.

## Introduction

Tick- and mite-borne infections are re-emerging across East Asia, and three co-circulate across much of Japan: scrub typhus (tsutsugamushi disease, caused by *Orientia tsutsugamushi* and transmitted by trombiculid mites), Japanese spotted fever (JSF, caused by *Rickettsia japonica* and transmitted by ixodid ticks), and severe fever with thrombocytopenia syndrome (SFTS, caused by the SFTS virus and transmitted principally by *Haemaphysalis longicornis* and *Amblyomma testudinarium*) [1–4]. All three are acarine-borne zoonoses with overlapping mammalian hosts, but they involve distinct vectors and ecologies and differ markedly in geographical distribution, seasonality, and case fatality [5–7]. Notably, scrub typhus is a mite-borne infection rather than a tick-borne one, a distinction central to interpreting its ecology.

These differences are epidemiologically consequential. Scrub typhus occurs throughout Japan except, historically, Hokkaido, and shows a geographically split seasonality—an early-summer and autumn pattern in northern regions versus an autumn–winter pattern in western and southern regions—because different *Leptotrombidium* mite species predominate [1,7]. JSF and SFTS, by contrast, have been concentrated in warmer western Japan and peak from late spring through summer [5,6]. SFTS is the most severe of the three, with a reported case fatality of approximately 20–30% [6,8]. Understanding where and, critically, when each infection occurs is relevant to timing public-health warnings, clinician awareness, and personal protective measures.

The public-health concern is greatest for SFTS, which is both severe and increasingly widely reported. Since it became notifiable in Japan in 2013, the annual number of reported cases has risen several-fold— approximately four-fold between 2013 and 2025—consistent with the nationwide increase reported through 2023 [8]. In parallel, the geographic footprint of notifications has broadened: historically concentrated in western Japan, SFTS has been reported from progressively more eastern and northern prefectures, and in 2025 the annual count reached a record high and the first case was reported from Hokkaido, Japan’s northernmost main island, presumed locally acquired [9]. Whether this broadening reflects true ecological range expansion, increasing clinician awareness and testing, or both cannot be determined from surveillance counts alone.

Environmental determinants of tick- and mite-borne disease have been studied mostly in the spatial dimension. We and others have shown that temperature, solar radiation, elevation, precipitation, and land cover characterize the endemic areas of these infections in Japan [5]. For SFTS and scrub typhus, meteorological time-series analyses have been reported from China and South Korea [10,11,19–23], and a recent prefecture-level study modeled JSF in Japan using multi-decadal climate data, finding that nationwide climate-only models predicted poorly and that region-specific information mattered [26]. A 2026 nationwide surveillance report of tick- and mite-borne diseases in Japan described the descriptive epidemiology of these infections [27]. However, the three diseases have not been compared nationally within a common distributed-lag framework that separates calendar season from within-season temperature variation.

Japan spans a broad latitudinal and climatic gradient and therefore provides a comparative setting in which to examine whether common temperature-associated windows can underlie geographically divergent seasonality. Because scrub typhus and SFTS affect rural populations across East and Southeast Asia, this framework may be relevant to climate-sensitive surveillance at the temperate margins of endemic areas beyond Japan. We examined: (i) whether JSF and SFTS notifications are higher at warmer temperatures while scrub typhus notifications are highest within a cool-temperate range; (ii) whether the estimated temperature of maximum notifications for scrub typhus is similar across regions after seasonal adjustment despite regionally divergent calendars; and (iii) whether the geographic centroid and upper-tail latitude and longitude of SFTS notifications shift over the study period.

## Methods

### Study design and reporting

We conducted a nationwide ecological time-series study of weekly notified cases of three tick- and mite-borne infections in Japan from 2013 to 2025, using only publicly available, aggregated data. Reporting follows the STROBE guideline (S1 Checklist). The outcome is counts of notifications, not directly measured incidence, and relative effects are interpreted as relative notification rates. We distinguish a descriptive seasonal thermal signature from a within-season temperature association (the association of week-to-week temperature anomalies with notifications after adjustment for calendar season).

Temperature was the primary exposure and solar radiation a secondary exposure; the analysis was not registered with a formal pre-specified protocol.

### Case data and weekly reconstruction

Weekly notifications by prefecture were obtained from the Infectious Diseases Weekly Report (IDWR) of the National Institute of Infectious Diseases and, from April 2025, the Japan Institute for Health Security [9] (extracted 22 July 2026). Scrub typhus and JSF have been notifiable since 1999 and SFTS since 4 March 2013. The period comprises 678 epidemiological weeks (including week 53 of 2015 and 2020); the IDWR issued 644 reporting intervals because 34 intervals each combined two calendar weeks. We built a complete, equally spaced 678-week grid: weekly counts were derived from the within-year cumulative column by a monotone (isotonic) reconstruction whose non-negative weekly increments were rescaled to sum exactly to each year’s final (year-end) cumulative total, verified for every disease × prefecture × year (sum of increments equal to the year-end cumulative to within 1×10^−6^; all increments non-negative). Downward corrections occurred in 51 prefecture-week records across 46 disease–prefecture–year series; the largest was a revision of Hiroshima JSF notifications in 2024 from 73 to 58. The reconciled totals are 5,462 scrub typhus, 4,906 JSF, and 1,246 SFTS, and the reconciled 2025 SFTS count is 191 (equal to the year-of-onset figure). The same reconciled series—including the monthly aggregation used for the descriptive figures—was used for the national, regional, season-adjusted, cross-validation, and geographic analyses. The 34 combined intervals (68 calendar weeks) had their outcome set to missing in the primary analysis (temperature retained for all 678 weeks to preserve the lag structure); sensitivity analyses used proportional allocation to the two constituent weeks, allocation of the combined-interval total to the closing week, and monthly aggregation of the reconciled series (S1 Data). The pre-notifiable weeks of SFTS (before 4 March 2013) were coded as missing at the common preprocessing stage. We report the 678 epidemiological weeks, 644 IDWR intervals, and the model-specific number of observations after lag exclusions (604 nationally; S1 Data).

### Meteorological and environmental data

Weekly meteorological variables—mean temperature (primary exposure), sunshine duration, total precipitation, and mean relative humidity—were obtained from the Japan Meteorological Agency [15] (prefectural-capital principal stations). Satellite-derived variables (solar radiation, land-surface temperature, NDVI, precipitation, soil moisture) were obtained from the JAXA JPMAP platform [16]; missing values were filled by linear interpolation within each series (S1 Code). Population-weighted (2020 census) regional and national series were constructed for both temperature and solar radiation. For each region and calendar week we constructed a temperature anomaly (observed minus the region-and-week long-term mean); the anomaly cross-basis used natural-spline knots common to all regions.

### Statistical analysis

We used distributed lag non-linear models with a temperature cross-basis (natural cubic spline, exposure df = 3 with tertile knots and boundary knots at the observed range; lag df = 3; maximum lag 8 weeks; reference 16.5°C), quasi-Poisson family, and a natural cubic spline of time for long-term trend. Regional blocks with fewer than 80 notifications of a disease were excluded to stabilize estimation; alternative thresholds (60, 100, 120) were examined in the analysis code (S1 Code). For the within-season estimand, each region was modeled with a region-specific cyclic P-spline of week-of-year (df = 5) and a region-specific long-term trend, and the season-adjusted regional reduced-coefficients were pooled by multivariate meta-analysis (REML), reporting I^2^, a prediction interval, and a leave-one-region-out predictive check that samples a new region from 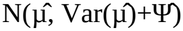. Confidence intervals for exposure–response curves, peak temperatures, and regional coefficients were obtained by a circular moving-block bootstrap of centered Pearson residuals (block = 10 weeks, 2,000 resamples; seed recorded), refitting the whole model per replicate; the season-adjusted pooled curve and its peak interval were obtained by resampling the entire two-stage REML pipeline (2,000 replicates). The overall-association and between-disease difference tests are model-based Wald tests and are reported as such. The temperature of maximum notifications and the proportion of bootstrap replicates with an interior (versus boundary) maximum were reported. Out-of-sample prediction was assessed by rolling-origin cross-validation (train 2013…Y, test Y+1; held-out years 2019–2025), estimating spline knots, trend, seasonal, and dispersion terms from the training data only; the primary metric was quasi-deviance. Solar radiation was compared with temperature by quasi-AIC using a common overdispersion parameter, explained deviance, and concurvity. SFTS geography used analytic rarefaction (2014–2025, target 60; 2013–2025 target 48 as sensitivity) and Theil–Sen/Mann–Kendall trend tests with a joint bootstrap propagating rarefaction uncertainty. Analyses used R 4.6.1 (dlnm 2.4.10, mvmeta 1.0.3, mgcv 1.9-4, pbs 1.1); code and data are provided (S1 Code, S1 Data).

### Ethics statement

This study used only publicly available, aggregated data with no access to individual-level or identifiable information; ethical review and informed consent were not required.

### Use of generative artificial intelligence

Generative artificial-intelligence tools, including Anthropic Claude (accessed via the Cowork and Claude Code interfaces) and OpenAI ChatGPT (GPT-5.6 Pro), were used to assist with code drafting, diagnostic review, figure-generation code, and language editing. The affected materials included the R analysis scripts, the figure-generation code, and manuscript wording. The author independently executed all code, compared numerical outputs against the source data, verified all citations, interpretations, and results, and approved the final content, and is responsible for its accuracy.

## Results

### Descriptive epidemiology

Over 2013–2025 (678 epidemiological weeks; 644 IDWR reporting intervals) we analyzed 5,462 scrub typhus, 4,906 JSF, and 1,246 SFTS reconciled notifications nationally (Table 1); all count-based results derive from this reconciled series. Weekly counts were low (median 1–5 per week), with frequent zero-count weeks (117 of 610 non-missing weeks [19.2%] for scrub typhus, 131 of 610 [21.5%] for JSF, and 206 of 603 [34.2%] for SFTS); regional analyses used six blocks for scrub typhus and JSF and four for SFTS (S1 Data). Scrub typhus notifications were essentially stable (annual range 290–534), whereas JSF rose from 175 (2013) to 674 (2025) and SFTS from 48 to 191—an approximately four-fold increase for each (Fig 1); the JSF increase is consistent with a reported nationwide rise over 2001–2020 [18], and a 2026 nationwide surveillance report likewise found scrub typhus stable and JSF and SFTS increasing, with these three diseases comprising most notified tick- and mite-borne infections [27].

**Fig 1.**
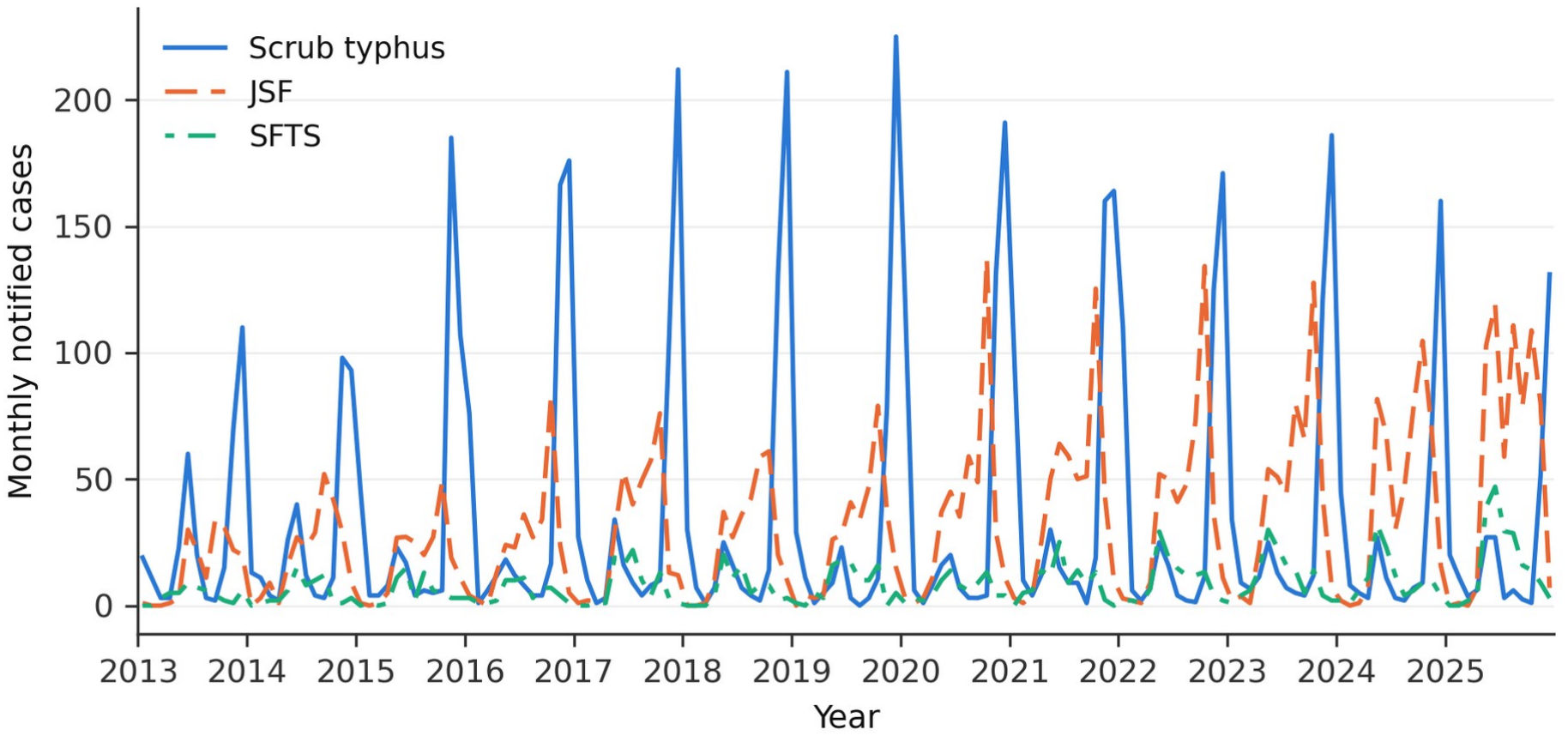
Monthly notified cases of scrub typhus (mite-borne), Japanese spotted fever, and SFTS, 2013–2025, from the reconciled series aggregated to month; pre-notifiable weeks of early 2013 are excluded for SFTS. Totals over the period: 5,462 scrub typhus, 4,906 JSF, 1,246 SFTS. Diseases are distinguished by both colour and line style.

**Table 1.** Descriptive statistics of weekly notifications, 2013–2025.

| **Disease** | **Total reconciled notifications** | **Contributing to weekly model** | **Annual range** | **Zero-count weeks, n (%)** | **Regional blocks included** |
|---|---|---|---|---|---|
| Scrub typhus (mite-borne) | 5,462 | 4,923 | 290–534 | 117 (19.2%) | 6 (excl. Hokkaido, Shikoku) |
| Japanese spotted fever | 4,906 | 4,576 | 175–674 | 131 (21.5%) | 6 (excl. Hokkaido, Tohoku) |
| SFTS | 1,246 | 1,119 | 48–191 | 206 (34.2%) | 4 (excl. Hokkaido, Tohoku, Kanto, Chubu) |

*Total reconciled notifications: non-negative weekly increments summing to each year's year-end cumulative total. Contributing to weekly model: after setting the 68 combined-interval weeks to missing. Zero-count weeks are of the non-missing weeks in the 678-week grid (610, 610, 603). Per-block counts and temperature support in S1 Data.*

### Seasonality differs by disease and, for scrub typhus, by region

The three infections showed distinct national seasonality (Fig 2A): SFTS peaked in early summer (June), JSF in autumn (October), and scrub typhus in December, with only a small fraction of scrub typhus between April and October. The national scrub typhus pattern masked a pronounced contrast (Fig 2B): in northern Japan (Hokkaido, Tohoku) notifications were bimodal (May–June and November), whereas in western Japan (Chugoku, Shikoku, Kyushu–Okinawa) they were concentrated in November–December.

**Fig 2.**
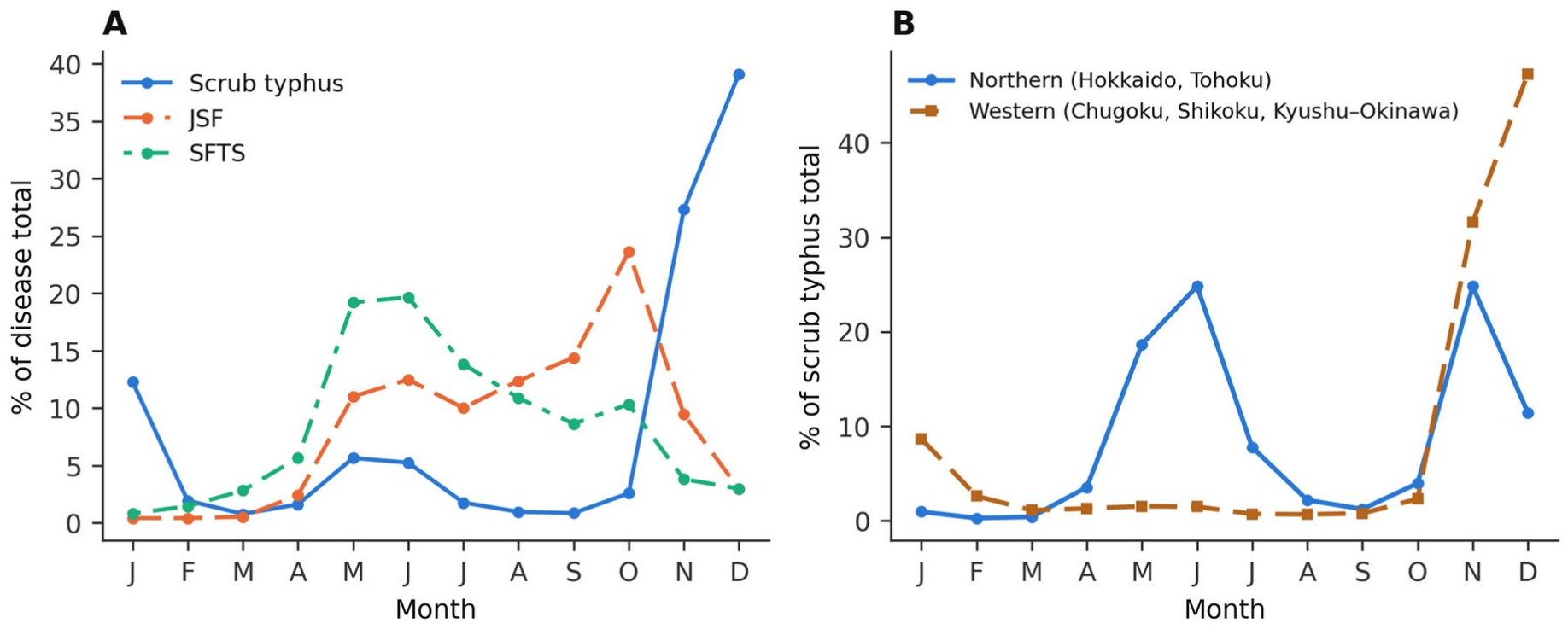
Seasonality. (A) National monthly distribution of notifications by disease (percentage of that disease’s total, Jan–Dec). (B) Scrub typhus in selected northern (Hokkaido, Tohoku) versus western (Chugoku, Shikoku, Kyushu–Okinawa) regions.

**Fig 3.**
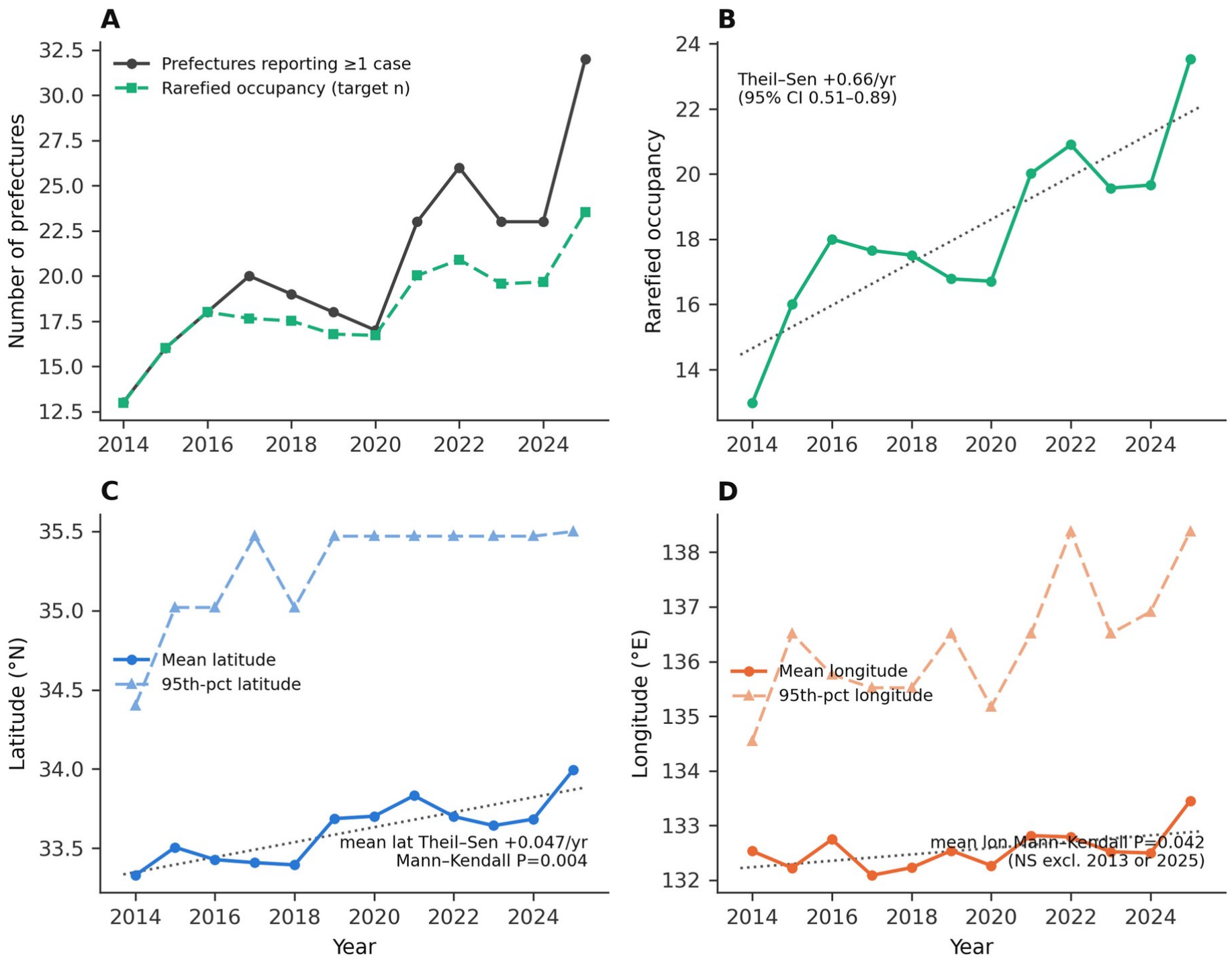
Geographic footprint of SFTS notifications, 2013–2025. (A) Prefectures reporting ≥1 case per year. (B) Rarefied occupancy (annual case counts standardized to 60; 2014–2025) with Theil–Sen trend. (C) Case-weighted mean and 95th-percentile (upper-tail) latitude with Theil–Sen trend. (D) Case-weighted mean and 95th-percentile (upper-tail) longitude with Theil–Sen trend. In C and D, solid = mean centroid, dashed = 95th-percentile. The upper-tail extent is not the single northernmost/easternmost case.

### Temperature and the timing of notifications (Analysis A, national)

The cumulative temperature–response associations differed among the diseases (Fig 4; Table 2). Relative to 16.5°C, scrub typhus notification rates followed an inverse-U shape with an interior maximum at a cool-temperate 14.5°C (95% CI 13.5–15.0; an interior maximum in 100% of bootstrap replicates). JSF showed no interior maximum (an interior maximum in only 23.5% of replicates): the predicted rate rose toward the upper boundary of the observed support. The SFTS association was a broad interior maximum at 20°C (95% CI 16.5–30.0), with predicted rates within 5% of the maximum across 18.0–22.5°C. Overall-association tests were significant for all three diseases using model-based Wald tests (all P < 0.001).

**Fig 4.**
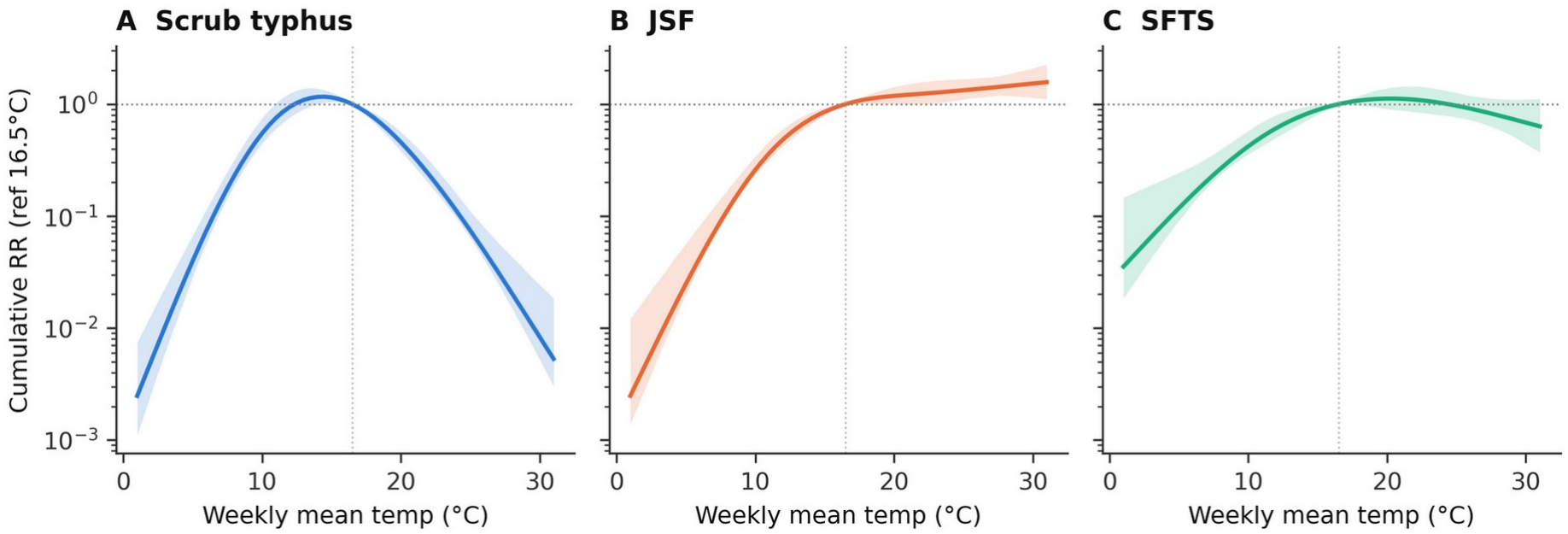
National cumulative temperature–response associations (Analysis A), separate panels, cumulative relative notification rate over lag 0–8 weeks versus weekly mean temperature (reference 16.5°C) on a logarithmic axis; bands are 95% CIs; common axis range; estimation over the 1st–99th-percentile support. JSF had no interior maximum; the SFTS maximum was a broad plateau (∼18–22.5°C).

**Table 2.**
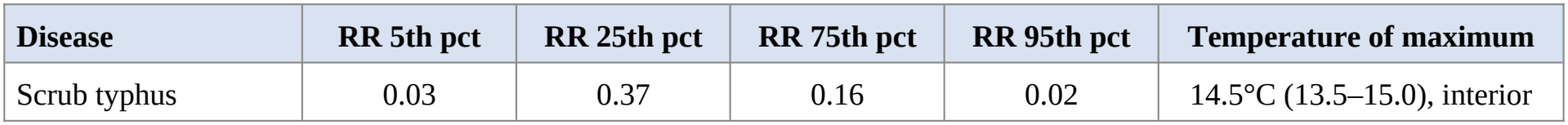
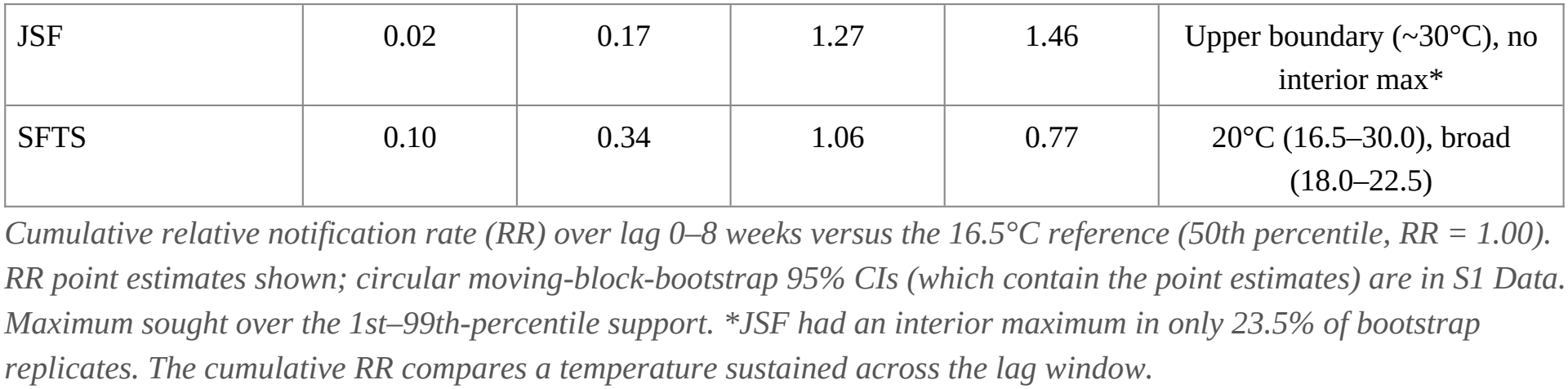
National cumulative temperature–response associations (Analysis A; 678-week grid).

| **Disease** | **RR 5th pct** | **RR 25th pct** | **RR 75th pct** | **RR 95th pct** | **Temperature of maximum** |
|---|---|---|---|---|---|
| Scrub typhus | 0.03 | 0.37 | 0.16 | 0.02 | 14.5°C (13.5–15.0), interior |
| JSF | 0.02 | 0.17 | 1.27 | 1.46 | Upper boundary (~30°C), no interior max* |
| SFTS | 0.10 | 0.34 | 1.06 | 0.77 | 20°C (16.5–30.0), broad (18.0–22.5) |

*Cumulative relative notification rate (RR) over lag 0–8 weeks versus the 16.5°C reference (50th percentile, RR = 1.00). RR point estimates shown; circular moving-block-bootstrap 95% CIs (which contain the point estimates) are in S1 Data. Maximum sought over the 1st–99th-percentile support. \*JSF had an interior maximum in only 23.5% of bootstrap replicates. The cumulative RR compares a temperature sustained across the lag window.*

### A cool-temperate maximum for scrub typhus is retained in the pooled season-adjusted analysis

From the descriptive seasonal-signature models the scrub typhus peak clustered between about 13°C and 18°C across the six included blocks (Fig 5A, C). To examine whether this reflects season rather than temperature, we re-fitted each region with a region-specific cyclic seasonal spline and trend and pooled the season-adjusted curves. The meta-analytic pooled temperature of maximum notifications remained cool-temperate after adjustment—13.5°C—but with a wide confidence interval from resampling the whole two-stage REML analysis (95% CI 2–19°C, 2,000 replicates) and an attenuated peak rate ratio (≈1.07), so the pooled optimum is cool in location but imprecise (Fig 5B). Between-region heterogeneity in the multivariate coefficients fell from about 82% to 17%; this reduction should be interpreted cautiously, because seasonal adjustment also markedly inflated the within-region estimation variance, and a lower I^2^ does not by itself imply precise estimation or true biological homogeneity. The individual season-adjusted regional optima were poorly identified (95% CIs spanning much of the range). In a leave-one-region-out check on the season-adjusted models that samples a new region including the between-region variance, the predictive windows were wide and four of six observed peaks fell within them (versus five of six for the descriptive signature models). We accordingly regard the cool-temperate maximum as a pooled, temperature-indexed seasonal regularity retained after adjustment, not as evidence of a region-specific causal thermal optimum.

**Fig 5.**
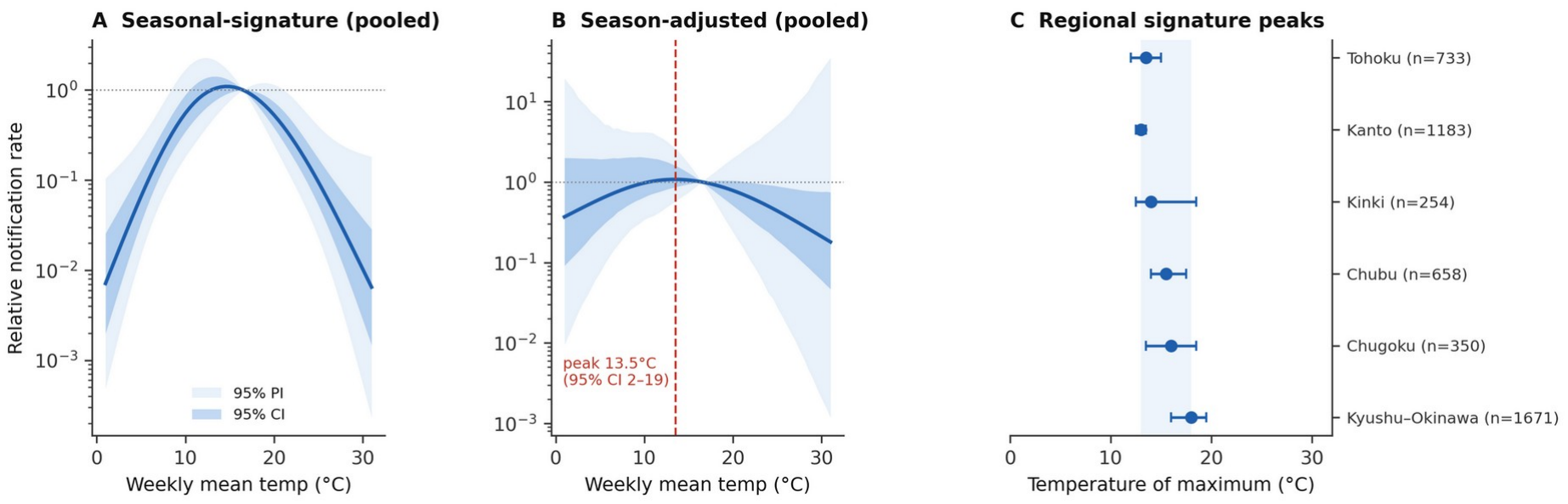
Scrub typhus regional analysis (Analysis B). (A) Pooled descriptive seasonal-signature temperature–response (multivariate meta-analysis) with 95% CI (darker band) and 95% prediction interval (lighter band). (B) Pooled season-adjusted temperature–response with 95% CI and 95% prediction interval from resampling the full two-stage analysis. (C) Estimated peak temperature per regional block (signature) with bootstrap 95% CI and the case count entering each model; vertical dashed line = 16.5°C reference.

### Within-season temperature associations and predictive value

Associations with within-season temperature anomalies were weak and imprecise: the pooled rate ratio for a +1 standard-deviation anomaly was 0.91 (95% CI 0.72–1.16) for scrub typhus, 1.05 (0.85–1.29) for JSF, and 0.84 (0.50–1.44) for SFTS, with directions consistent with the exposure–response shapes but most intervals including the null. In leakage-free rolling-origin cross-validation (held-out years 2019–2025), the best-performing model differed by disease (by quasi-deviance, season-only for scrub typhus, temperature-only for JSF, and season-plus-temperature for SFTS), and adding temperature to a calendar-season model did not significantly improve out-of-sample deviance for any disease (Wilcoxon P = 0.94, 0.94, and 0.47); for scrub typhus it worsened prediction (per-model deviances in S1 Data). With only seven folds the test has limited power, but we found no clear evidence that temperature improved out-of-sample prediction beyond calendar season, even though the seasonal thermal signatures were pronounced.

We therefore present temperature as a characterization of seasonal timing rather than as a demonstrated tool for short-term early warning; a predicted-versus-observed calibration plot is shown in Fig S3.

### Robustness and solar radiation (sensitivity and secondary analyses)

The national temperature associations were robust to how the merged-interval weeks were handled: the estimated peak was identical or nearly identical across the primary missing-data approach, proportional allocation, and closing-week allocation (scrub typhus 14.5°C throughout; JSF at the upper boundary; SFTS 20°C, 19°C with closing-week allocation), with the monthly analysis of the reconciled series giving broadly consistent peaks (scrub typhus 15.5°C, JSF 23.5°C, SFTS 20.5°C; S1 Data). Temperature and solar-radiation bases were highly collinear (concurvity R^2^ = 0.88); using a common overdispersion parameter, adding solar radiation improved the quasi-AIC only for scrub typhus (ΔQAIC −66) and worsened it for JSF (+5) and SFTS (+10); explained deviance changed negligibly. The independent weekly contribution of solar radiation was therefore limited and inconsistent, and temperature was retained as the primary meteorological exposure (S1 Fig; S1 Data).

### Geographic footprint of SFTS notifications

The geographic footprint of SFTS notifications broadened over the study period (Fig 3). The number of prefectures reporting at least one case rose from 13 (2013) to 32 (2025); the number reporting in two consecutive years rose from 11 to 22; and analytic rarefaction (2014–2025, target 60) that holds the annual case count constant also increased (Theil–Sen +0.66 prefectures/year), with a joint bootstrap propagating rarefaction uncertainty giving a 95% CI of 0.51–0.90 that excludes zero; the broadening therefore persisted after standardization for annual notification volume. The notification distribution shifted northward—case-weighted mean latitude +0.047°/year (Mann–Kendall P = 0.004) and upper-tail (95th-percentile) latitude +0.064°/year (P < 0.001)—and, less consistently, eastward: the case-weighted mean longitude rose +0.058°/year (P = 0.042 overall) but this was no longer significant after excluding either 2013 or 2025 (P ≈ 0.15), whereas the upper-tail longitude trend remained significant (+0.24°/year, P = 0.005). In 2025 the annual count reached a record (191 notifications) and included the first reported case from Hokkaido, presumed locally acquired [9]; the upper-tail extent is not equated with the single northernmost case (S1 Data).

## Discussion

In this nationwide, 13-year ecological time-series study, weekly mean temperature was associated with the seasonal timing of three tick- and mite-borne infections in Japan in disease-specific, delayed, and non-linear ways. JSF and SFTS were warm-season infections, whereas scrub typhus notification rates were highest within a cool-temperate range. For scrub typhus, the pooled season-adjusted exposure–response retained a cool-temperate maximum. However, adjusted region-specific optima were poorly localized, within-season anomaly associations were imprecise, and temperature did not improve prediction beyond calendar season. We therefore interpret this finding as a pooled temperature-indexed seasonal regularity rather than evidence of a region-specific causal thermal optimum, and we do not claim that a shared thermal window has been shown to unify the regionally divergent seasonality at the mechanistic level. To our knowledge this is the first nationwide analysis to compare the temperature-associated seasonality of these three infections within a single distributed-lag framework; a concurrent 2026 nationwide surveillance report described the descriptive epidemiology of these diseases [27], and our contribution lies in the common DLNM comparison, the separation of within-season temperature from calendar season, the regional season-adjusted meta-analysis, and the case-standardized analysis of SFTS occupancy rather than in the descriptive trends themselves.

The contrasting exposure–response shapes are biologically plausible. JSF and SFTS are transmitted by ixodid ticks whose questing activity and developmental rates increase with warmth [1–3]; the lower SFTS rate at the highest temperatures is consistent with reports from China that SFTS notifications decline above ∼28°C [10]. Scrub typhus, transmitted by *Leptotrombidium* chigger mites, instead showed higher notification rates at cool-temperate temperatures, consistent with the autumn–winter and spring activity of the relevant mite stages [1,7,11]. A recent Japanese study of JSF found that nationwide climate-only models predicted poorly and region-specific information mattered [26]—consistent with our observation that temperature carried pronounced seasonal signal but limited incremental short-term predictive value, and that national and regional relationships differ.

Several factors that covary with temperature over the year—the predominant *Leptotrombidium* species, chigger generation and development, host abundance, agricultural and forest activity, rainfall and humidity, and health-seeking behavior—could contribute to the shared descriptive window, so we interpret it as a testable ecological regularity rather than an established mechanism; the meta-regression of regional peak on latitude was suggestive but not significant (−0.57°C per degree, P = 0.11, n = 6). Our earlier spatial study found that solar radiation and land cover characterize the endemic areas of JSF and SFTS [5]; here solar radiation was collinear with temperature and improved fit only for scrub typhus, consistent with the possibility that radiation and land-cover variables are more relevant to spatial than to weekly temporal variation—a hypothesis for a unified spatiotemporal model.

The broadening geographic footprint of SFTS persisted after standardization for annual notification volume by rarefaction. The northward shift of the latitude centroid was statistically significant, whereas the eastward shift of the longitude centroid was significant overall but not after excluding either the first or last year, so we describe the eastward component more tentatively. These changes parallel the continued rise in notifications [8] and echo the climate-associated poleward spread reported for other tick-borne diseases [24,25]. Nonetheless, rarefaction adjusts only for annual notification volume, not for changing testing and awareness, inter-prefecture detection differences, or the mismatch between residence and place of infection, and this study was not designed to attribute change to climate; we therefore describe a broadening reporting footprint rather than a demonstrated climate-driven range expansion.

Clinically, clinicians in newly affected regions should include SFTS in the differential diagnosis of acute febrile illness with thrombocytopenia after outdoor exposure. More broadly, the disease-specific seasonal temperature signatures identify when warnings and preventive measures may be most warranted—early summer for SFTS, autumn for JSF, and, for scrub typhus, a cool-temperate window that falls in spring in the north and late autumn in the west.

### Limitations

First, the outcome is notifications by notification week, so the lag structure conflates biological delay with care-seeking and reporting delay. Second, weekly counts derived from cumulative differences can mix new, delayed, and corrected reports; peaks were concordant across outcome reconstructions, but merged-week handling remains an approximation. Third, residual first-order autocorrelation was present for scrub typhus (lag-1 autocorrelation 0.34) and JSF (0.16) but not SFTS (0.004; Ljung–Box P = 0.97); we therefore used moving-block bootstrap inference for the exposure–response and peak intervals, but some residual dependence may remain and the model-based Wald tests do not account for it. Fourth, although the pooled cool-temperate maximum persisted after seasonal adjustment, individual regional optima were poorly identified and within-season anomaly associations were weak, so the finding is a pooled regularity, not a demonstrated regional or short-term causal effect, and residual seasonal confounding cannot be excluded. Fifth, temperature did not significantly improve out-of-sample prediction beyond calendar season. Sixth, a population-weighted national series is dominated by metropolitan prefectures; we emphasized the regional analysis. Seventh, station temperatures may not represent the site of infection, and residence is not necessarily the place of infection. Eighth, JSF had no interior temperature maximum and the SFTS maximum was broad (18–22.5°C), so single-point optima should not be over-interpreted. Ninth, SFTS was notifiable only from March 2013, so its first year is partial and anchors a rarefaction sensitivity analysis. Tenth, changing testing and awareness may affect notification trends and the apparent footprint. Eleventh, the study was not designed to attribute change to climate. Twelfth, the regional meta-analysis (n = 6) and the leave-one-region-out and cross-validation analyses are exploratory and internal, not prospective.

## Conclusions

Across Japan, weekly temperature was associated with disease-specific, delayed, and non-linear patterns in reported scrub typhus, Japanese spotted fever, and SFTS. For scrub typhus, the pooled season-adjusted exposure–response retained a cool-temperate maximum, but individual regional optima were poorly identified, within-season anomaly effects were imprecise, and temperature did not clearly improve prediction beyond calendar season; we therefore report a pooled, temperature-indexed seasonal regularity rather than a region-specific causal optimum. The geographic reporting footprint of SFTS broadened, shifting northward (and, more tentatively, eastward) and persisting after standardization for annual notification volume. These findings offer a temperature-indexed characterization of seasonal timing that may inform regional surveillance if validated prospectively, but do not establish a causal thermal mechanism or climate-driven range expansion.

## Data Availability

All underlying data derive from publicly available sources: the Infectious Diseases Weekly Report (National Institute of Infectious Diseases and, from April 2025, the Japan Institute for Health Security), the Japan Meteorological Agency, and the JAXA JPMAP platform. The complete analytic archive (derived data and R code) will be deposited in a public repository upon acceptance.

https://id-info.jihs.go.jp/

## Supporting information captions

**S1 Checklist**. STROBE checklist for observational studies (provided separately).

**S1 Code**. R analysis scripts and self-contained, relative-path data/code archive (run_all.R).

**S1 Data**. Supporting tables and numerical results (single workbook; cited by sheet name), including per-block counts and temperature support, the reconciliation log, outcome-reconstruction and other sensitivity analyses, regional and pooled peaks (signature and season-adjusted) with bootstrap intervals, leave-one-region-out results, rolling-origin cross-validation, solar model comparison, and the SFTS geography indices and trend tests.

## Supporting information captions

**S1 Fig.**
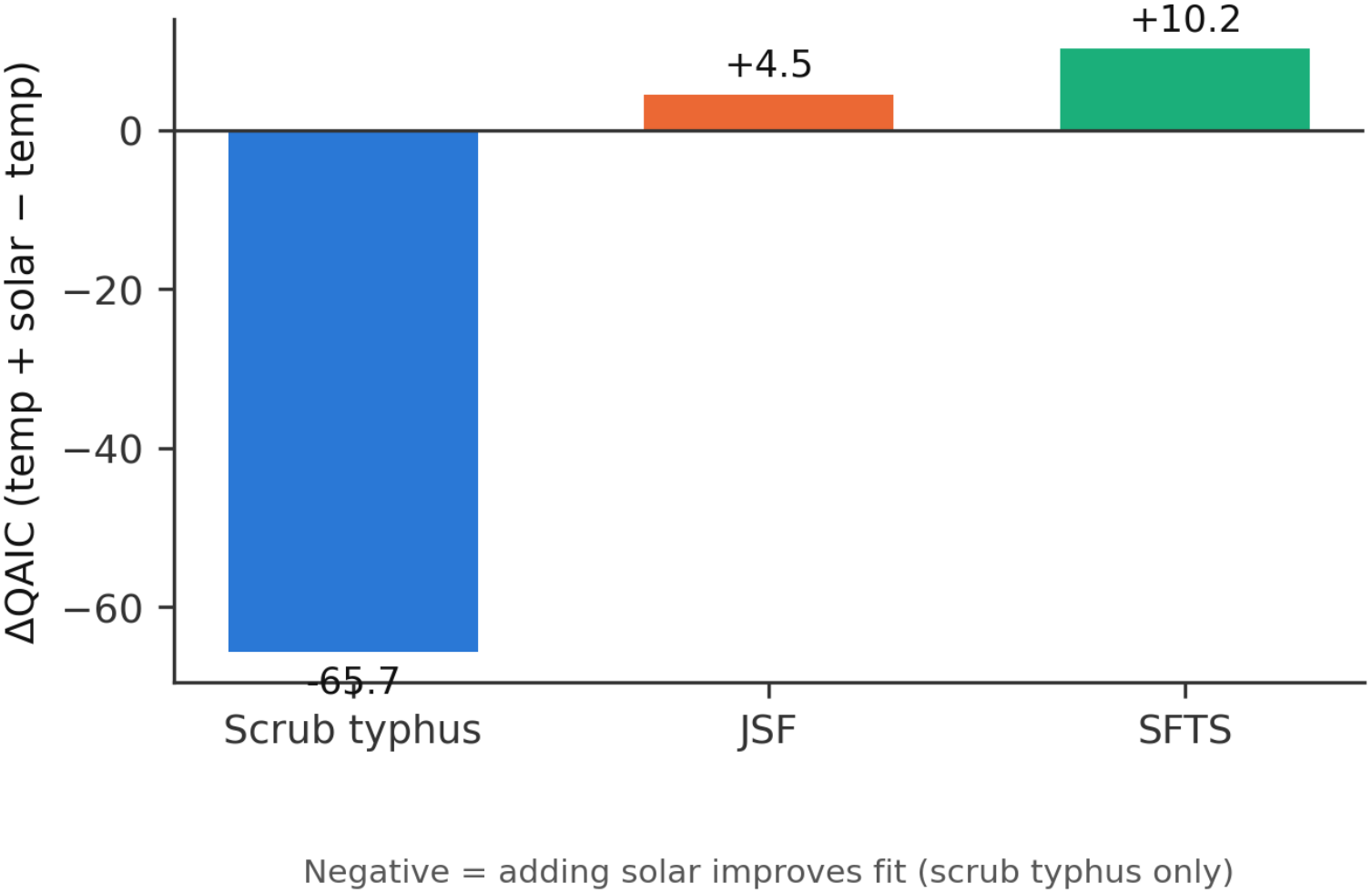
Model-comparison for adding solar radiation to the temperature model: change in quasi-AIC (temperature + solar minus temperature) by disease, using a common overdispersion parameter. Negative values indicate improved fit (scrub typhus only). Temperature and solar bases were highly collinear (concurvity R^2^ = 0.88).

**S2 Fig.**
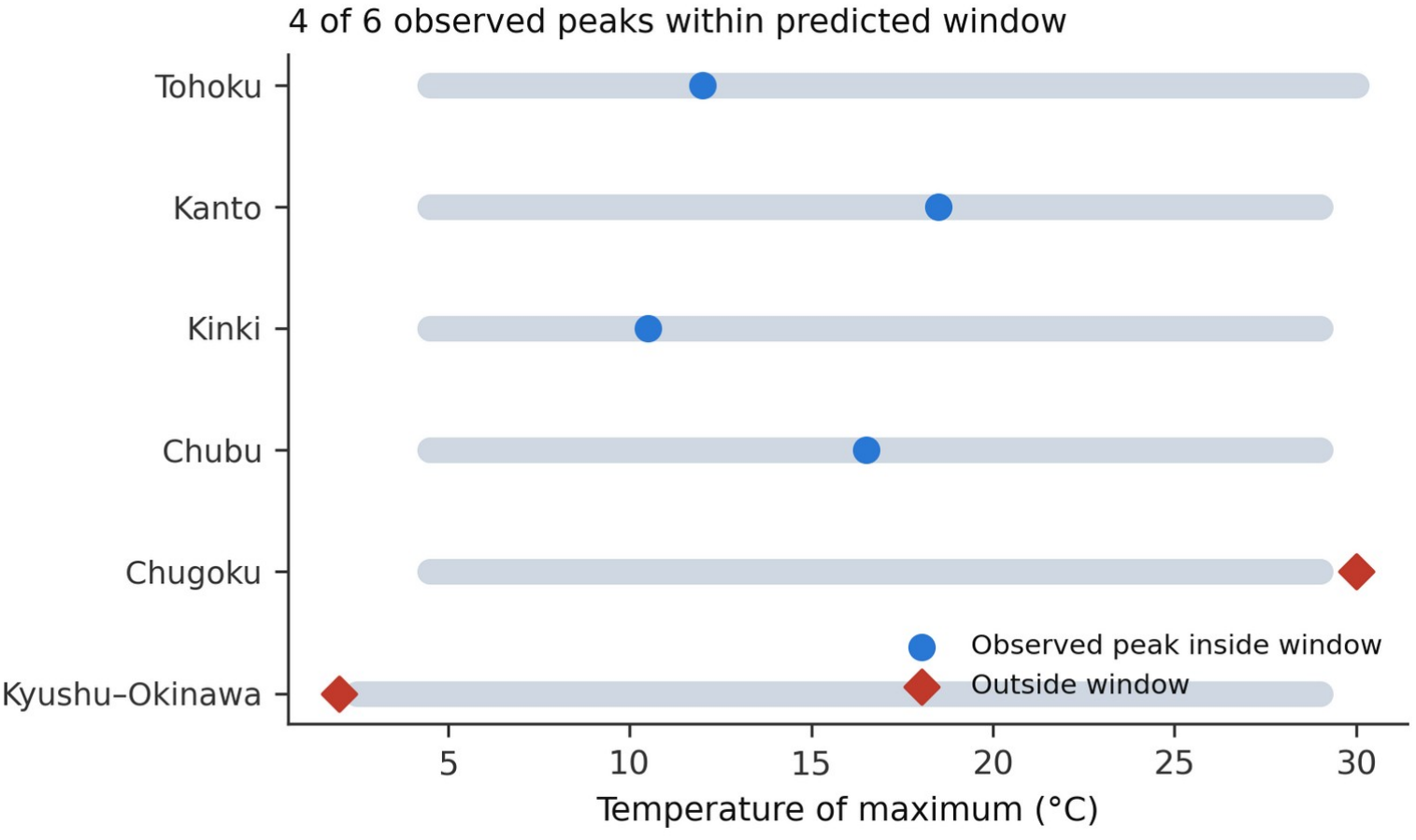
Exploratory leave-one-region-out analysis for scrub typhus on the season-adjusted models: each block’s observed peak (point) versus the window predicted from the other blocks including the between-region variance (shaded band); four of six observed peaks fell within the predicted windows.

**S3 Fig.**
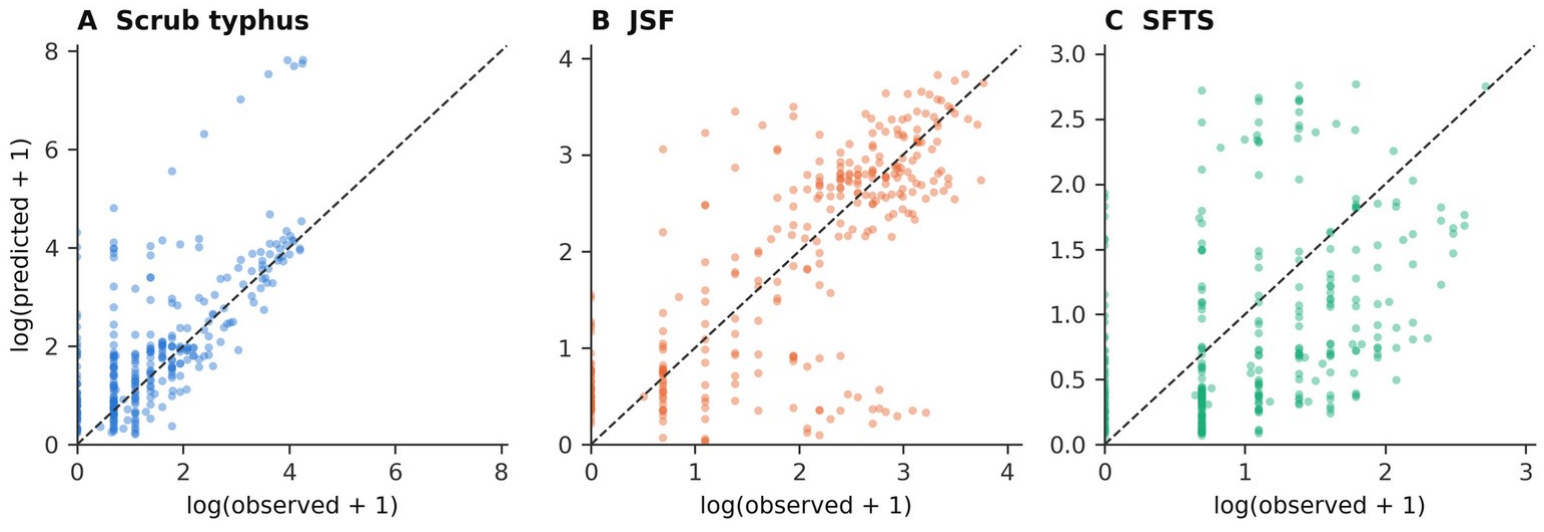
Rolling-origin cross-validation (held-out years 2019–2025): predicted (season + temperature) versus observed weekly notifications, by disease, on log(x+1) axes with the 1:1 line, illustrating calibration. Points far above the line (e.g., scrub typhus) indicate over-prediction; per-model deviance comparisons are in S1 Data.

## Declarations

### Data availability

All underlying data derive from publicly available sources: the IDWR (National Institute of Infectious Diseases and, from April 2025, the Japan Institute for Health Security), the Japan Meteorological Agency, and the JAXA JPMAP platform. The complete analytic archive is provided as Supporting Information (S1 Code) and will additionally be deposited in a public repository upon acceptance. It contains the disease × prefecture × epidemiological-week notification data (current-week count, cumulative count, derived reconciled increment, correction and combined-week flags), the 678-week national and block grids, the meteorological and environmental exposures, population weights, the underlying values for the figures, a README, a data dictionary, an renv lockfile with package versions, and the R scripts (including the sensitivity analyses and figure-source generation) run by run_all.R using only relative paths; source(“run_all.R”) reproduces the reconciled data, tables, figure source data, sensitivity analyses, and a numeric verification log that asserts the reconciled totals and the 2025 SFTS count.

### Ethics

Publicly available aggregated data only; ethical review and informed consent were not required.

